# Reconstructing the whole colon from colonoscopy video alone: a simulation study against CT colonography

**DOI:** 10.64898/2026.12.01.26369442

**Authors:** Yong Bae Kim, Donghyoun Lee

## Abstract

**Purpose:** Lesion locations recorded at colonoscopy are often wrong. In simulation, we examined how accurately pretrained models reconstruct the whole colon and the endoscope’s position along it from video alone, and where their errors arise.

**Methods:** Withdrawal videos with a human-like pace were rendered inside computed tomography (CT) colonography of 63 patients. Depth from VGGT-Ω in overlapping 120-view windows, matches from MASt3R and perspective-n-point pose estimation reconstructed the endoscope path. Each video was also processed in reverse, and the two runs were averaged to cancel order-dependent scale drift. Settings chosen in 30 tuning patients were applied once to 33 test patients.

**Results:** Global trajectory error was 34.9 mm (straight line, 94.7 mm), 231 of 258 major bends were reproduced, and the reconstructed wall lay a median of 7.2 mm from the CT surface. Positions along the colon, scaled to the true length, were off by a median of 2.9 cm (maximum, median 8.7 cm). Drift was associated with the number of joins between depth windows. Averaging lowered the maximum error in 30/33 patients and the global error in 22/33, against pre-specified thresholds of 26 and 23.

**Conclusion:** The shape of the whole colon was reconstructed from video alone. The endoscope’s position along the colon was more accurate than an estimate from elapsed withdrawal time, but its maximum error remained about 9 cm. Scale drift must be reduced before such maps can help to locate findings.

## 1 Introduction

During colonoscopy, the location of a lesion is recorded as a colonic segment or an insertion distance, and both are often wrong because the colon loops and pleats along the endoscope shaft. Of 661 lesions, 151 were misplaced relative to surgical findings [1], 21.6% of carcinomas were assigned to the wrong segment [2], and half of the misplaced lesions changed surgical management [3]. Resection sites must also be found again at surveillance, and 5% of scars were not identified [4]. A quarter of adenomas are missed [5]. Computer-aided detection, now available even on a smartphone [6], finds polyps but neither specifies where along the colon they lie nor shows which mucosa was never inspected.

A three-dimensional (3D) map of the whole colon, with the endoscope located in it, could do both. Simultaneous localisation and mapping (SLAM) has been adapted to colonoscopy with learned depth [7] or topological maps [8] and tested on silicone phantoms [9] and CT-based virtual colonoscopy [10]. Camera motion estimated from video has also been used to index position along the colon and to classify colonic segments [11]. CudaSIFT-SLAM tracks real colonoscopies in real time, but on full phantom withdrawals it built 10–22 separate maps, each aligned to the truth on its own [12]. Such scores describe local rather than whole-colon accuracy [13]. Three-dimensional foundation models, networks pretrained on large image collections, estimate depth, camera poses and correspondences from uncalibrated video [14–17]. Foundation models have also been adapted to endoscopic depth [18]. A single camera, however, cannot measure absolute size, and over a 1–2 m withdrawal the reconstructed size changes gradually along the sequence (scale drift) [19] unless scale is recovered, for example from the fall-off of the endoscope’s light [20]. VGGT reconstructions also shrink with distance from the first frame of each window [21], whereas combining forward and backward processing improves accuracy in stereo odometry [22].

This study aimed to evaluate, in simulated withdrawals with known truth, how accurately a training-free approach locates the endoscope along the whole colon, and to identify where its errors arise by processing each video in both time directions.

## 2 Methods

### 2.1 Data and design

#### CT colonography and landmarks

Supine CT colonography of 63 patients was obtained from the public National CT Colonography Trial [23–25]. The lumen was segmented in 3D Slicer [26], and the centreline and colonic segments were extracted automatically. An endoscopist placed four landmarks (hepatic and splenic flexures, sigmoid–descending and rectosigmoid junctions) on a 3D view in 34 patients (29 tuning, 5 test). In the other patients they were placed automatically. Landmarks were defined on CT and not confirmed endoscopically.

#### Simulated withdrawals

A pinhole camera (960 × 720 pixels, 90° horizontal field of view) was withdrawn along the centreline from 2 cm short of the caecal end to 5 cm from the anal verge. It looked along the centreline with a smooth random deviation of up to 8°, stayed at least 3 mm from a rigid, synthetically textured wall, was lit by a point light at the lens and did not rotate about its axis. Earlier virtual colonoscopies moved at constant speed [27]. Here, progress over time was resampled from four withdrawals by a gastroenterologist in the silicone phantom of the Colonoscopy 3D Video Dataset (C3VD) [9], keeping stops and re-advances (31% of frames moved toward the caecum; Fig. 1a; details in Online Resource 1). Test withdrawals lasted a median of 6.2 min (range 4.2–9.0) at an assumed 30 frames/s. Every tenth frame (3 frames/s) was used, chosen among 1, 3 and 5 frames/s by the lowest absolute trajectory error (ATE; Sect. 2.5) of single runs in ten tuning patients.

**Figure 1.**
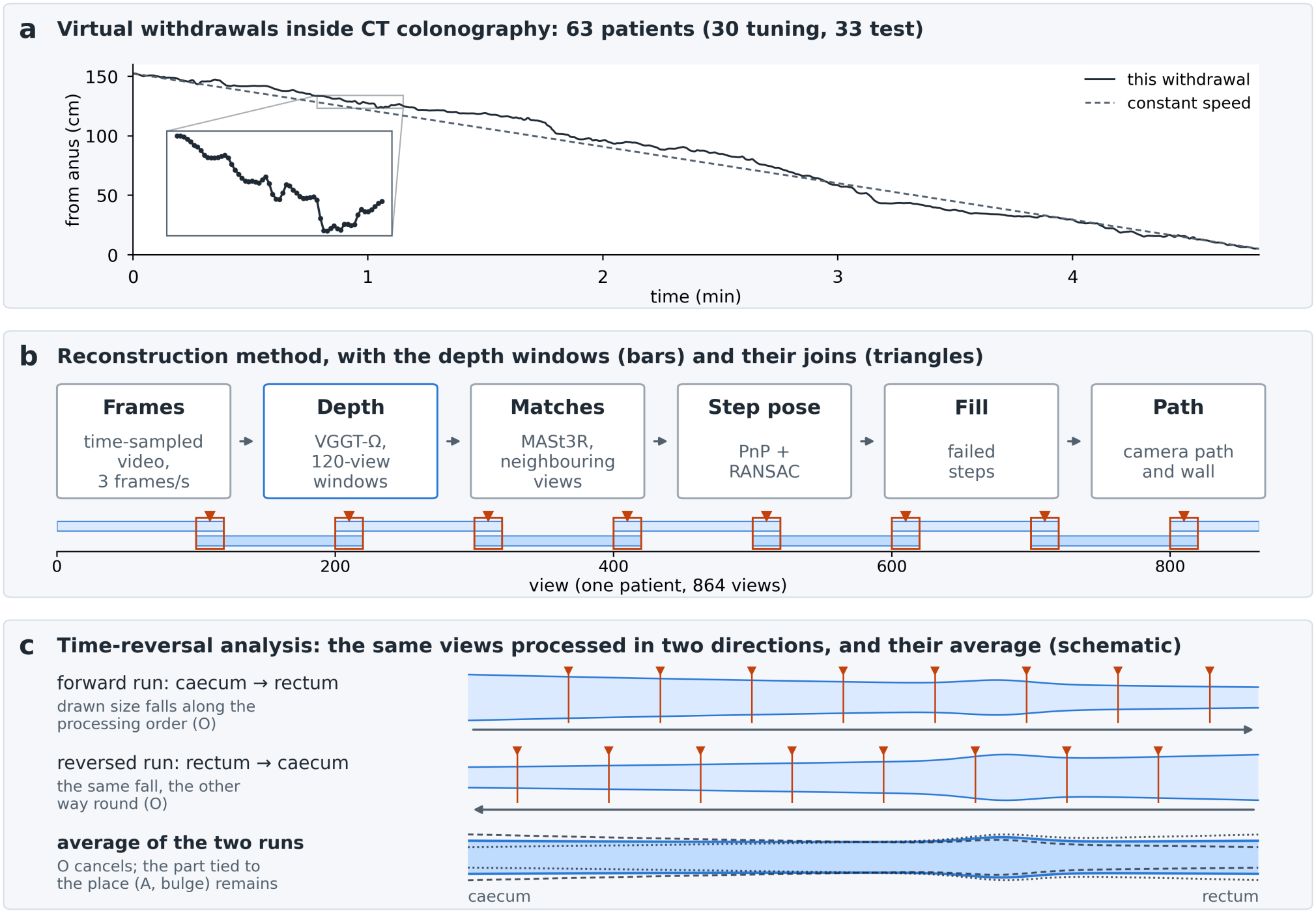
Study overview. (a) Distance from the anus over time in one simulated withdrawal with a human-like pace (dashed line, constant speed; inset, a stop and a re-advance). (b) The training-free reconstruction method, with depth windows of 120 views sharing 20 views and the depth scale passed on at each join (triangles). (c) Time-reversal analysis (schematic). Band thickness shows the size at which each part of the colon is drawn. The order-dependent distortion (*O*) reverses with the processing direction and cancels in the average, whereas the direction-independent distortion (*A*) remains

#### Phantom videos

The four C3VD full-withdrawal videos, with camera paths from an electromagnetic tracker of unreported accuracy, were undistorted to the same pinhole format, sampled every eighth to tenth frame and used as an additional test.

#### Design

Settings were chosen in 30 patients (tuning set) and applied once to the other 33 (test set). Windows of 120 views were to replace 60-view windows if they lowered the median global ATE in the tuning set by more than 5% without raising the median maximum along-colon error, a rule fixed before any result of the full method or of the test set. Analyses of window joins were added later and are exploratory.

### 2.2 Reconstruction method

Released model weights were used without further training and without global optimisation of the camera path (bundle adjustment or loop closure; Fig. 1b). Implementation details are given in Online Resource 1.

- *Depth*. VGGT-Ω [15], a 3D foundation model, predicted depth in windows of 120 consecutive views, neighbouring windows sharing 20 views. Each window was scaled to the previous one by the median depth ratio in the shared views. We call this step a join.
- *Matches and pose*. MASt3R [16], an image-matching model, matched grid points between consecutive views. The points were lifted to 3D with the predicted depth, and the camera motion between views was solved by perspective-n-point estimation with random sample consensus (RANSAC) [28]. Matching and solver settings are given in Online Resource 1. The scale of the path therefore follows the depth.
- *Failed steps*. A step between two views failed when fewer than 40 matches, or fewer than 25% of them, agreed with the solved motion (inliers), and the previous motion was then repeated.
- *Frame insertion (tested in the tuning set)*. A step was weak when it had fewer than 150 inliers. At failed and weak steps and their neighbours, the four video frames between the two views were inserted, and the reconstruction was run once more. Frame insertion was not selected (Sect. 3.1).

All computations ran on one workstation with a 12-core processor (Ryzen 9 5900X; AMD), 128 GB of memory and two graphics cards with 24 GB of memory each (GeForce RTX 3090; NVIDIA), under Ubuntu 24.04 with Python 3.12 and PyTorch 2.11.

### 2.3 Time-reversal analysis and two-direction averaging

To separate drift caused by the order of processing from drift that does not depend on it, the same frames were processed caecum-first (forward) and rectum-first (reversed), as has been done to show motion bias in visual odometry [29]. Each reconstructed path was cut into 14 pieces of equal length, and the drawn size of each piece was compared with its true size. A straight line fitted to the logarithm of these sizes along the colon gave each run’s scale distortion, the size of the rectal end relative to the caecal end (1, no distortion). Order-dependent distortion reverses when the video is processed backwards, whereas direction-independent distortion does not. They were obtained as the square root of the ratio of the two runs’ distortions (*O*) and as their geometric mean (*A*) (Fig. 1c).

In averaging, the length of each step between consecutive views was expressed in each run as a fraction of that run’s total path length, and the forward step was rescaled to the mean of the two fractions, keeping its direction. This rule (a plain mean, without smoothing) was chosen among four candidates in the tuning set. If processing order makes a stretch too large in one run and too small by the same factor in the other, the mean largely cancels this error, whereas distortion common to both runs is not corrected. Averaging therefore assumes that the two runs drift as mirror images.

The number of joins grows with video length and falls as windows lengthen. We hypothesised that drift grows with the number of joins and varied it through frame rate and window size.

### 2.4 Comparison methods and simple references

Four published methods were run from their released code on the same frames of the first ten test patients. They were the camera poses predicted by VGGT-Ω itself, CUT3R [17], VGGT-SLAM [30] with its authors’ settings (scored on its keyframes) and MASt3R-SLAM [31] with default and relaxed settings. The relaxed MASt3R-SLAM thresholds were chosen in the tuning set and run with a memory-saving solver that was identical to the original on short clips. On two TUM RGB-D sequences [32], the authors’ programs reproduced published accuracy (MASt3R-SLAM 1.6 and 0.9 cm; VGGT-SLAM 2.5 and 1.4 cm), and CUT3R gave 4.9 and 4.0 cm at its 90-view evaluation length, although it was trained on 4–64 views. None was designed for 850–1,500 views of a tube. A straight line served as a reference without shape and elapsed time (constant speed) as a reference without image analysis.

### 2.5 Outcomes and statistics

#### Trajectory and position along the colon

The primary outcome was global ATE, the root-mean-square camera-position error after one similarity transformation [33]. The along-colon position of each view was its cumulative signed displacement along the viewing axis multiplied by the true colon length, which was compared with the truth at nodes every 30 mm. With true camera poses, this read-out gave a median maximum error of 14.6 mm in test patients (its floor). For each patient we report the median (typical) and the largest (maximum) node error. For comparison with multi-map evaluations, ATE was also computed after aligning 14 pieces separately (piecewise ATE). We also report landmark displacement, segment lengths and major bends (local maxima of the true turning angle ≥ 60°, measured between chords of about 60 mm on either side of a node) reproduced within 20°.

#### Reconstructed wall

Depth points were taken from every view at every sixth pixel within 60 mm of the camera. With averaging, each view’s points were rescaled by the averaging correction around that view (running median over nine views). The points were placed with the reconstructed cameras, aligned to the CT by the transformation used for global ATE and compared with 2 million points spread uniformly over the CT surface. Accuracy was the median distance from wall points to the nearest CT point, and completeness the share of the CT surface within 10 mm of a wall point, including surface the camera never saw.

#### Pre-specified test and statistics

Averaging was pre-specified to succeed if it lowered the maximum along-colon error in ≥ 26/33 test patients and global ATE in ≥ 23/33. These counts correspond to two-sided sign-test *p* values of 0.001 and 0.035. Two sensitivity analyses used single forward passes with 60-view windows. One used constant-speed rendering of the same duration in the first ten test patients, and the other a 720 × 720 view at 120° in ten tuning patients. Paired comparisons used two-sided Wilcoxon signed-rank tests, or sign tests where marked, without multiplicity adjustment. Values are medians [interquartile range, IQR].

## 3 Results

### 3.1 Window joins and drift (tuning set)

In first runs of ten tuning patients, the scale distortion of the forward run grew with the number of joins, from 0.58 at a median of 8 joins to 14.0 at 42, with a positive correlation within each of the ten patients. Doubling the window length halved the number of joins (median 23 to 11; Fig. 2a) and reduced the direction-independent distortion from 2.34 to 1.22 (smaller in 28/30), leaving the order-dependent distortion dominant (0.59, below 1 in 27/30; Fig. 2d). Within each window size, the direction-independent distortion correlated with the number of joins (*ρ* = 0.36 with 60-view and 0.47 with 120-view windows). The order-dependent distortion correlated with it with 60-view windows (*ρ* = 0.37) but not with 120-view windows (*ρ* = −0.13).

**Figure 2.**
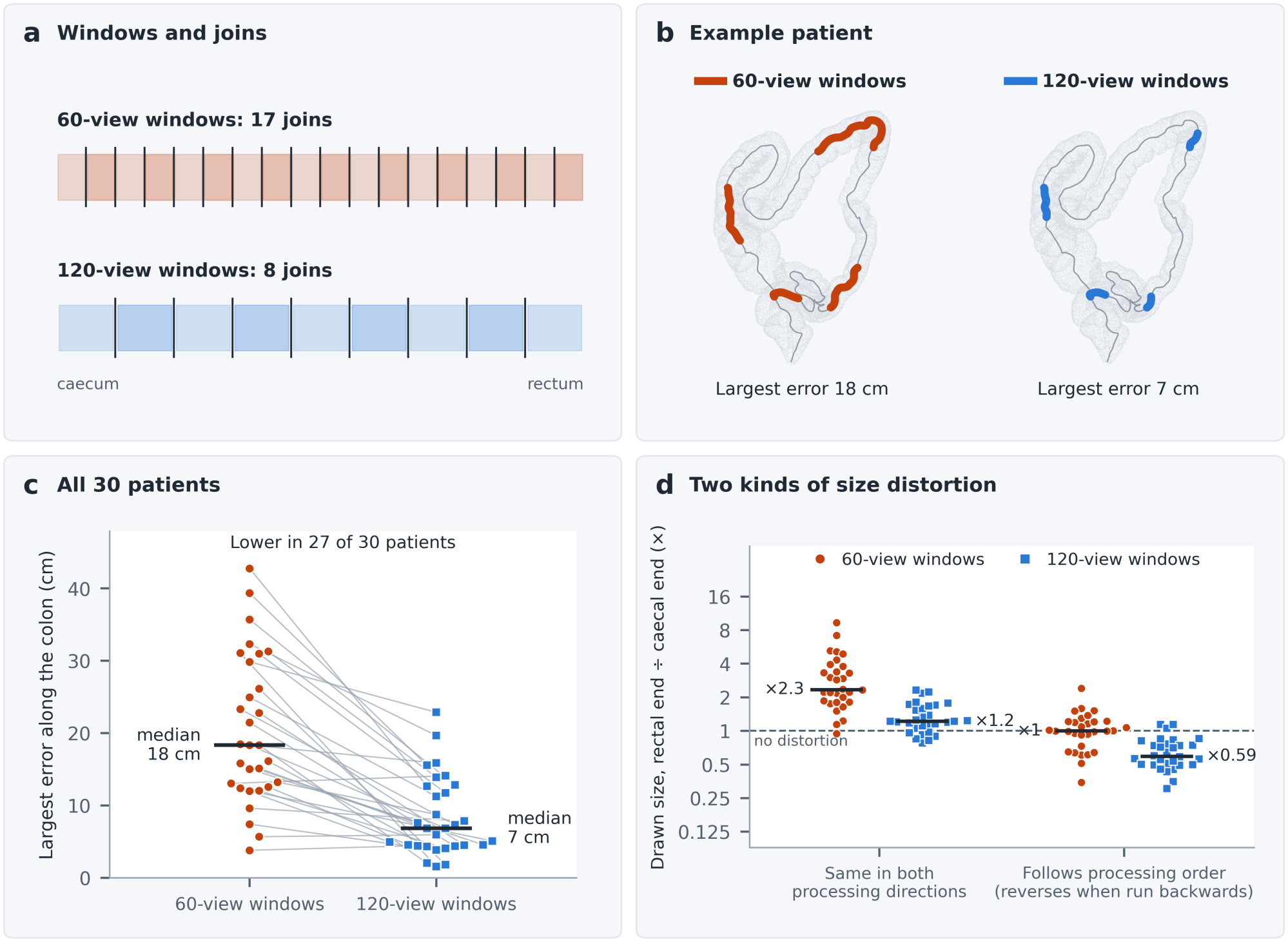
Window joins and error in the tuning set. (a) Views of the patient in Fig. 1 in 60- and 120-view windows (black lines, joins). (b) The same patient’s CT colon, with a thick line from the true position of each landmark to its reconstructed position. (c) Largest along-colon error in 30 patients (lines, patients; bars, medians). (d) Direction-independent and order-dependent distortion, the size of the rectal end relative to the caecal end (1, no distortion)

The window rule selected 120-view windows (global ATE 30.4 vs. 36.4 mm; maximum along-colon error 68 vs. 183 mm, lower in 27/30; Table 1, Fig. 2b, c). Frame insertion did not help (110 to 133 mm with 120-view windows; lower in 12/30) and was not used. Averaging the two directions lowered the maximum error with 120-view windows (110 to 68 mm; lower in 22/30; *p* = 0.005) and with 60-view windows (218 to 183 mm; lower in 22/30; *p* = 0.03). With frame insertion, averaging gave 84 mm with 120-view windows (68 vs. 84 mm; lower without insertion in 19/30; *p* = 0.15) and 296 mm with 60-view windows. The final method therefore used 120-view windows, no frame insertion and two-direction averaging.

**Table 1.** Ablation in the tuning set (30 patients; median [IQR])

| Depth windows | Runs | Global ATE (mm) | Max along-colon error (mm) | Direction-independent distortion | Order-dependent distortion |
|---|---|---|---|---|---|
| 60 views (10 shared) | One direction | 40.5 [35.0–45.9] | 218 [119–297] |  |  |
|  | One direction, frame insertion | 42.3 [35.7–49.6] | 282 [199–403] |  |  |
|  | Two directions | 36.4 [31.3–43.3] | 183 [127–289] | 2.34 | 1.00 |
|  | Two directions, frame insertion | 41.8 [30.8–46.1] | 296 [189–374] | 3.47 | 0.87 |
| 120 views (20 shared) | One direction | 29.7 [26.0–39.2] | 110 [77–166] |  |  |
|  | One direction, frame insertion | 31.1 [22.2–38.5] | 133 [72–200] |  |  |
|  | Two directions | 30.4 [20.2–38.2] | 68 [44–124] | 1.22 | 0.59 |
|  | Two directions, frame insertion | 25.6 [21.2–37.1] | 84 [57–121] | 1.35 | 0.65 |

One direction is a single run without inserted frames, and two directions are the forward and reversed runs averaged. Frame insertion is described in Sect. 2.2. Distortions are given as the size of the rectal end relative to the caecal end (1, no distortion).

### 3.2 Test set

All 33 reconstructions were completed (median 1,118 views [1,035–1,275]; failed steps 0.7% forward and 1.2% reversed). With averaging, global ATE was 34.9 mm [23.5–46.5] (2.0% of colon length; Table 2, Fig. 3b), and 231 of 258 major bends were reproduced within 20°. Along-colon positions were off by a median of 29 mm [17–58] per patient (maximum 87 mm [41–118]), and landmarks lay a median of 7–42 mm from their true distance from the caecum (Fig. 3c, d). Fig. 4 shows an example test patient. Fitted in 14 pieces, the ATE with averaging was 2.8 mm [2.1–3.8] and that of a straight line 13.1 mm.

**Table 2.** Final method, simple references and published methods in the test set (median [IQR])

| Method | *n* | Global ATE (mm) | Along-colon error, typical (mm) | Along-colon error, maximum (mm) | Bends within 20° |
|---|---|---|---|---|---|
| *All test patients* |  |  |  |  |  |
| One direction | 33 | 35.8 [27.3–50.6] | 70 [40–112] | 155 [99–201] | 230/258 |
| Two directions, averaged | 33 | 34.9 [23.5–46.5] | 29 [17–58] | 87 [41–118] | 231/258 |
| Straight line | 33 | 94.7 [93.0–104.7] | — | — | — |
| Elapsed time (post hoc) | 33 | — | 46 [32–63] | 149 [119–169] | — |
| *First 10 patients* |  |  |  |  |  |
| One direction | 10 | 30.0 [27.1–51.7] | 51 [37–92] | 146 [87–191] | 71/80 |
| Two directions, averaged | 10 | 29.0 [25.5–42.7] | 38 [18–68] | 84 [46–109] | 72/80 |
| VGGT-Ω cameras | 10 | 89.9 [70.9–97.5] | — | 556 [490–1357] | 25/80 |
| CUT3R | 10 | 109.2 [100.9–128.3] | — | 4925 [2689–8890] | 22/80 |
| VGGT-SLAM (keyframes) | 10 | 100.6 [90.2–106.0] | — | — | — |
| MASt3R-SLAM, default | 10 | 95.1 [82.3–110.3] | — | 1031 [895–1081] | 51/80 |
| MASt3R-SLAM, relaxed | 8 | 112.7 [102.0–115.5] | — | 1558 [1382–1694] | 43/62 |

**Figure 3.**
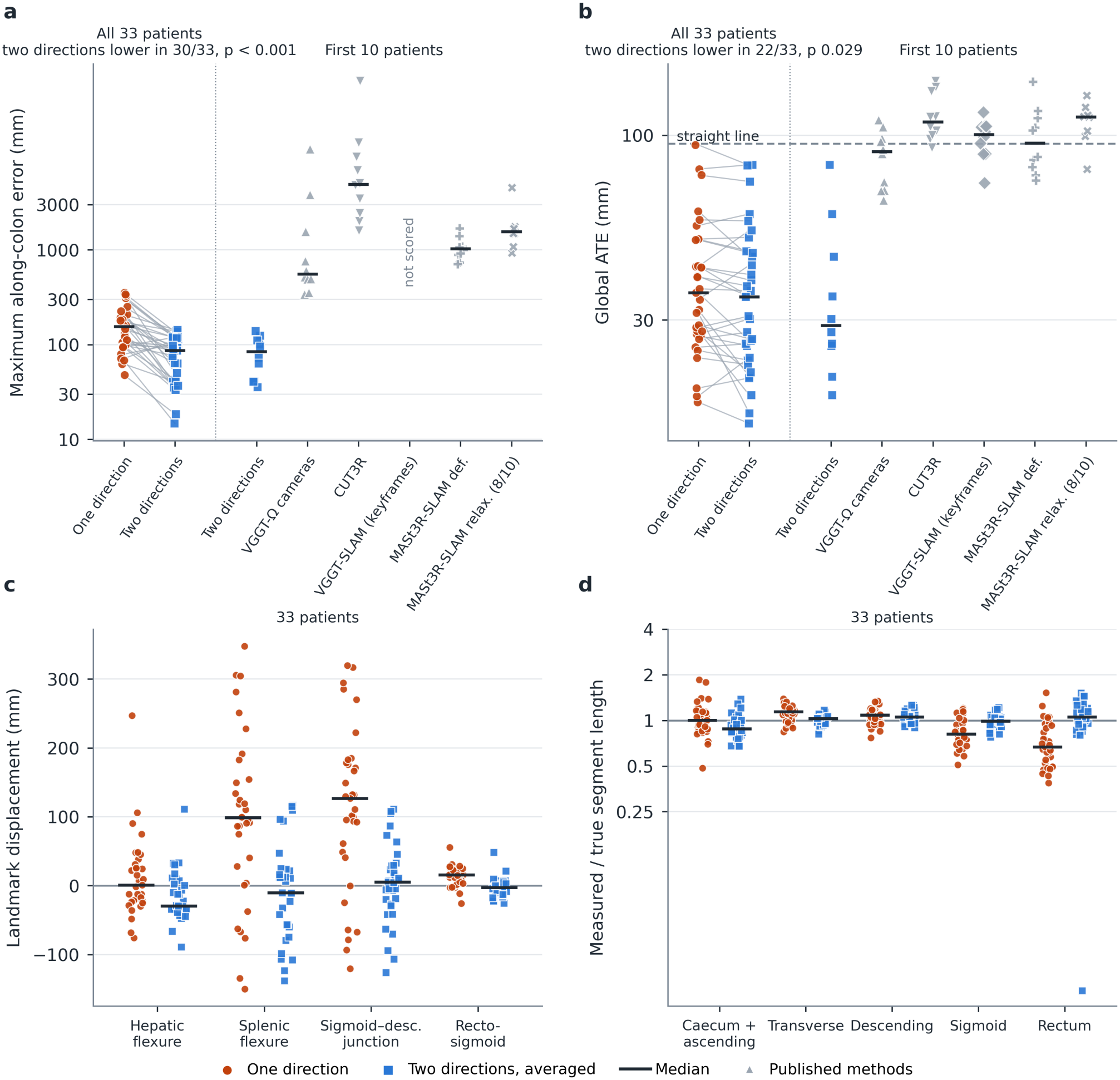
Test set. (a) Maximum along-colon error and (b) global ATE (log scales) for one direction (circles) and two directions averaged (squares) in 33 patients, and for the latter and the published methods in the first ten (VGGT-SLAM, global ATE on keyframes only); dashed line, a straight line; grey lines join the same patient. (c) Landmark displacement from the caecum (measured− true) and (d) measured/true segment length. Bars, medians

**Figure 4.**
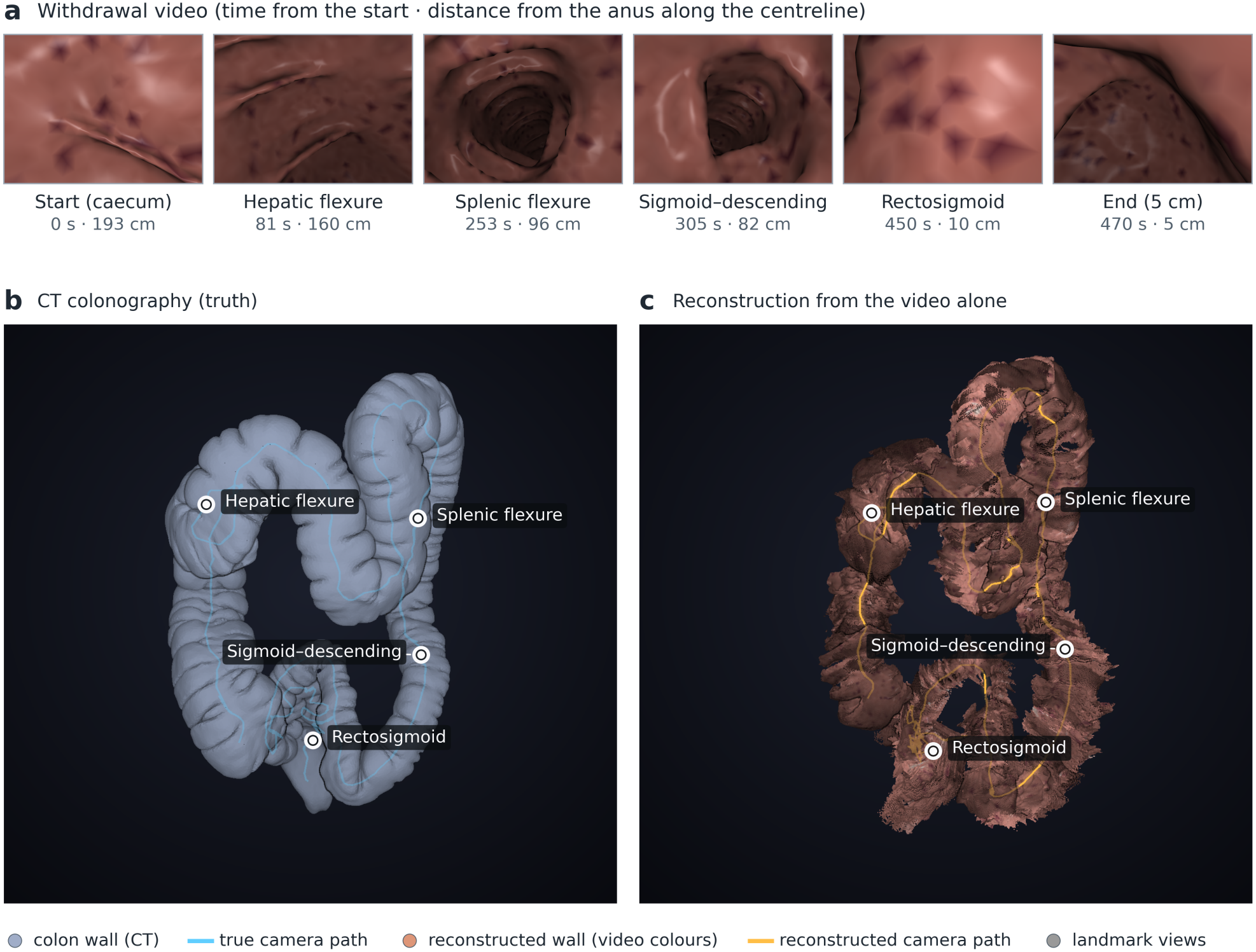
Example test patient. (a) Frames of the 470-s withdrawal. (b) CT colon wall and true camera path. (c) Reconstruction from the video alone with averaging, with wall points coloured from the frames and the camera path, placed on the CT by one similarity transformation. Global ATE 27.7 mm; maximum along-colon error 96 mm; median wall distance 5.6 mm (video, Online Resource 2)

After the same single alignment, the reconstructed wall lay a median of 7.2 mm [5.4–9.4] from the CT surface (90th percentile, 20.7 mm) and came within 10 mm of 61% [48–69] of it. Wall distance followed global ATE (Spearman *ρ* = 0.85) but was far smaller than the along-colon error, which suggests that the path was displaced mainly along the tube, where a displaced wall still lies on the surface.

Averaging lowered the maximum along-colon error from 155 to 87 mm in 30/33 patients (Wilcoxon signed-rank test, *p* < 0.001), which met its pre-specified threshold. Global ATE changed from 35.8 to 34.9 mm and was lower in 22/33 (*p* = 0.029), one short of its threshold. The forward run drew the rectal end smaller in 26/33 patients (0.63), and the reversed run drew it larger in 31/33 (1.90). Averaging lowered the typical error in the first ten patients (51 to 38 mm) and in the other 23 (70 to 28 mm; Table 2).

Elapsed time gave a typical along-colon error of 46 mm [32–63] and a maximum of 149 mm [119–169]. The averaged path had a lower typical error (29 mm; lower in 24/33; *p* = 0.025) and a lower maximum error (87 mm; lower in 32/33; *p* < 0.001). When the true landmark positions were given, the forward run interpolated between them better than elapsed time (typical error 9 vs. 23 mm; lower in 31/33).

### 3.3 Published methods, phantom and sensitivity analyses

Every published method had a larger global ATE than the averaged path (90–113 vs. 29 mm), close to that of a straight line (Table 2). The difference held in all ten videos for CUT3R, VGGT-SLAM and MASt3R-SLAM with default settings (sign test *p* = 0.002) and in 9/10 for the VGGT-Ω cameras (*p* = 0.021). MASt3R-SLAM lost tracking part-way and did not recover, and with relaxed settings it returned no valid cameras in two videos. VGGT-SLAM was scored on its keyframes (29–42% of views), on which our averaged path reached 30.0 mm. On the four phantom videos, the averaged path reached 33.7 mm against the tracked path (4.2% of its length; straight line, 110.7 mm) and reproduced 5 of 8 major bends (Fig. 5). The direction-independent distortion was 1.57 and the order-dependent distortion 0.60. Averaging changed the maximum along-colon error from 63 to 60 mm and global ATE from 33.5 to 33.7 mm, and each was lower in two of the four videos.

**Figure 5.**
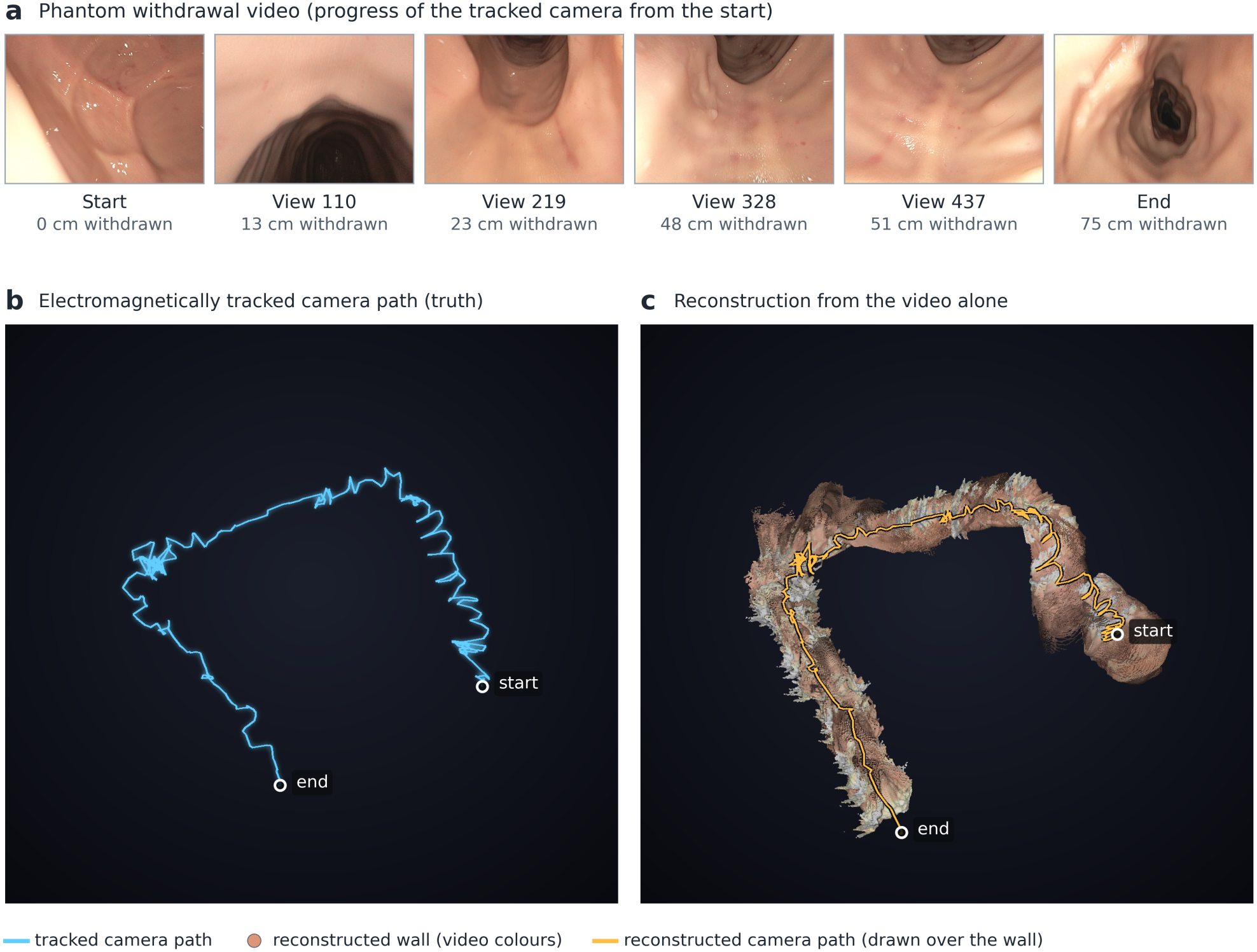
Phantom video closest to the median of both errors. (a) Frames of the withdrawal. (b) Electromagnetically tracked camera path. (c) Reconstruction from the video alone with averaging, placed on the tracked path by one similarity transformation. Global ATE 34.5 mm; maximum along-colon error 56 mm. The frames are adapted (undistorted and resized) from the C3VD dataset [9] under CC BY-NC-SA 4.0 (https://creativecommons.org/licenses/by-nc-sa/4.0/)

In the sensitivity analyses, constant-speed rendering did not change the accuracy of single runs (global ATE 45.0 vs. 49.5 mm; lower in 6/10; sign test *p* = 0.75), whereas the wider square view (120°) increased failed steps (1.2 vs. 0.4%) and global ATE (54.1 vs. 40.3 mm; higher in 9/10).

Typical and maximum along-colon errors are the median and the largest error of each patient. Published methods were run in the first ten test patients. Their typical error was not computed, and VGGT-SLAM returns cameras for keyframes only. MASt3R-SLAM with relaxed settings returned valid cameras in 8 of 10 videos. A maximum error longer than the colon arises when a reconstructed path folds back.

## 4 Discussion

A training-free approach reconstructed the course of the whole colon from simulated video. The reconstructed wall lay a median of 7.2 mm from the CT surface. The endoscope’s position along the colon was less accurate. Typical errors were about 3 cm and maximum errors about 9 cm. Both were smaller than those of elapsed time. Flexures and junctions were displaced by a median of 1–4 cm. The scale was taken from the truth and the rendering was favourable. These results therefore show what may be attainable and do not show clinical readiness. The reconstruction was more informative between known landmarks, which suggests combining it with landmark recognition.

Drift common to both directions was associated with the number of window joins and was reduced by longer windows. Its cause is not established. Averaging assumes that the two runs drift as mirror images. It met its pre-specified threshold for the along-colon error but not for global ATE (22/33 against 23). Averaging therefore corrected distances along the colon more than the shape of the path.

Single-alignment errors and simple references were needed to interpret the results. Fitting 14 pieces separately shrank the ATE of the averaged path 12-fold and scored even a straight line at 13.1 mm. Elapsed time gave a typical error of 46 mm without image analysis. We therefore suggest reporting long endoscopic sequences with a single global alignment and simple references [13]. The published methods were designed for short sequences of everyday scenes and were run without adaptation, so the comparison shows their off-the-shelf behaviour rather than a ranking.

### Limitations

The simulated colon was rigid and synthetically textured, without fluid, blur, torque or looping, and the camera stayed near the centreline. Its pace, taken from four phantom withdrawals, was probably more uniform than in practice, which may favour elapsed time. In vivo, the endoscope straightens and shortens the colon, so the colon seen during withdrawal may differ from that on CT colonography. Scale was taken from the truth, whereas in practice it must come from the video, for example from light fall-off [20]. Each direction took a median of 12 min per video on one graphics card (Sect. 2.2), so the reconstruction is not a real-time result. Colonoscopes typically have a 140–170° field of view, and a 120° view already degraded the results. Landmarks were not confirmed endoscopically. Lesion localisation and coverage were not measured, and other reconstruction approaches and public synthetic sequences were not tested.

## 5 Conclusion

In simulation, the shape of the whole colon was reconstructed from video alone. With two-direction averaging, the endoscope’s position along the colon was more accurate than an estimate from elapsed withdrawal time, but its maximum error remained about 9 cm. Scale drift, which was associated with the joins between depth windows, must be reduced before such maps can help to locate findings.

## Data Availability

The CT colonography scans are publicly available from The Cancer Imaging Archive (National CT Colonography Trial, ACRIN 6664; https://doi.org/10.7937/K9/TCIA.2015.NWTESAY1), and the phantom videos from the C3VD dataset (https://durrlab.github.io/C3VD/). Code and per-patient results produced in this study will be released publicly upon journal publication and are available from the corresponding author upon reasonable request until then.

https://durrlab.github.io/C3VD/

## Supplementary information

**Online Resource 1** Code, per-patient results and design chronology (ZIP)

**Online Resource 2** Video of the reconstruction of the example test patient (MP4)

## Declarations

### Ethics approval and consent

Not required, because only public, de-identified data were used.

### Data and code availability

CT scans and phantom videos are public (Sect. 2.1). Code, per-patient results and the design chronology are provided for review as Online Resource 1 and will be released on publication.

### Use of artificial intelligence

Claude (Anthropic; Claude 5 models), a large language model, was used under the first author’s direction for analysis code and literature search. The authors checked all results against the result files and are responsible for the text.

### Prior presentation and preprint

Part of this work, with an earlier design, was submitted as an abstract to ESGE Days 2027. A preprint is posted on medRxiv (https://doi.org/10.64898/2026.12.01.26369442).

### Author contributions

Y.B.K. designed the study, performed the analysis and wrote the manuscript. D.L. interpreted the clinical results and revised the manuscript. Both authors approved the final version.

